# Hierarchical intent-driven synthesis: A closed-loop neuro-IDE architecture combining heterogeneous neural classifiers and large language models for autonomous code generation

**DOI:** 10.64898/2026.12.18.26370833

**Authors:** I Putu Bagus Erix Wijaya, Aprilian Gevindo, Ismi Nur Azizah, Muthia Amanda

## Abstract

Brain-computer interfaces based on scalp electroencephalography can support hands-free interaction, but character-by-character input can make complex tasks such as programming slow. We propose Hierarchical Intent-Driven Synthesis (HIDS), an architecture that combines a discrete intent decoder, a motor imagery decoder, and a language-model interface. We evaluated the two decoders separately using five-fold stratified cross-validation. On 45 left- and right-hand motor imagery trials from Subject 1 of the public PhysioNet dataset, common spatial patterns with Fisher linear discriminant analysis achieved 73.33% mean accuracy and a Cohen’s kappa of 0.471. On 300 simulated inner speech trials spanning four commands, Welch spectral features with a random forest achieved 80.00% mean accuracy and a Cohen’s kappa of 0.733. A support vector machine, logistic regression, and Fisher linear discriminant analysis achieved 78.00%, 70.00%, and 48.33% accuracy, respectively. The software demonstration uses predefined code examples to illustrate how an intent can select a task and a motor imagery gate can approve or reject a proposal. These benchmarks provide preliminary evidence for component selection. Validation of the integrated workflow requires human inner speech recordings and prospective user testing.

**Author Summary:** Brain-computer interfaces can help people interact with a computer using signals recorded from the scalp. Entering one character at a time can make tasks such as writing software slow and tiring. We designed an interface that uses a brief command to indicate what a program should do. A language model then drafts the code, and a separate brain signal associated with imagining a hand movement lets the user accept or reject the draft before it runs.

We evaluated the two signal decoders separately. For the hand-movement decoder, we used existing recordings from one participant who imagined moving the left or right hand. For the imagined-speech decoder, we used simulated signals representing four commands. These experiments help us understand how the two decoders behave under controlled conditions. The next step is to test the imagined-speech decoder with recordings from people and to evaluate whether the complete interface helps users carry out real tasks. This work offers a design that future studies can test with people who may benefit from hands-free computing.

## Introduction

Non-invasive brain-computer interfaces (BCIs) translate scalp electroencephalography (EEG) activity into external control commands without neurosurgical risk [1, 2]. Despite substantial progress in P300 and steady-state visual evoked potential (SSVEP) spellers, assistive communication BCIs still predominantly rely on character-level transduction, requiring users to sustain visual attention on flickering matrices [3–5]. Consequently, even modern hybrid P300-SSVEP spellers achieve information transfer rates (ITRs) of 28 to 42 bits/min, corresponding to only a few words per minute [3, 5, 6]. Whereas viable for basic messaging, character-level entry is fundamentally inadequate for software engineering, where syntactic precision—brackets, indentation, and operators—renders single-bit decoding errors catastrophic and induces severe cognitive fatigue [7–11].

To overcome character-level bottlenecks, two major research directions have emerged. First, deep learning architectures such as EEG Conformer [12], ATCNet [13], and foundation models like LaBraM [14], CBraMod [15], and BIOT [16] learn spatial-temporal representations directly from raw EEG. However, these models contain hundreds of thousands to millions of trainable parameters, demanding large multi-session datasets and graphics processing unit (GPU) acceleration while offering no semantic abstraction beyond discrete class labels [17, 18]. Second, recent EEG-to-text frameworks—most notably DeWave [19], Thought2Text [20], and NeuroLM [21]—project EEG embeddings into large language models (LLMs) such as BART, LLaMA, and Mistral. Although these systems enable open-vocabulary text decoding, they operate as open-loop translators: they rely heavily on LLM language priors, require expensive fine-tuning, and lack a deterministic human-in-the-loop mechanism to reject hallucinated or suboptimal outputs [22, 23].

In this article, we propose Hierarchical Intent-Driven Synthesis (HIDS), a closed-loop neural integrated development environment (Neuro-IDE) designed specifically for autonomous, keyboard-free software generation. Rather than forcing low signal-to-noise ratio (SNR) scalp EEG to encode character-by-character syntax or unconstrained open-vocabulary tokens, HIDS establishes a clear division of cognitive labor across three complementary models: a random forest (RF) ensemble operating on Welch power spectral density (PSD) features to decode discrete inner speech intents, a common spatial patterns (CSP) plus Fisher linear discriminant analysis (LDA) decoder to operate an asynchronous motor imagery Neuro-Review Gate, and a frozen LLM synthesis engine that translates verified intents into executable Python code [9, 10].

This study proposes a workflow that delegates code drafting to a language model and uses separate neural decoders for semantic intent and motor review. We compare classifiers on a public single-participant motor imagery benchmark and a four-class synthetic inner speech benchmark. A software demonstration illustrates the proposed review workflow with predefined examples.

### Related work and research gap analysis

To contextualize the architectural and algorithmic contributions of HIDS, we systematically evaluate six recent landmark studies (2022–2025) spanning hybrid speller BCIs, transformer-based EEG decoders, inner speech benchmarks, and EEG-LLM frameworks [3, 12, 13, 19, 20, 24].

1. Hybrid P300-SSVEP Spellers: Recent hybrid spellers [3, 5] combine frequency-enhanced row-column P300 and SSVEP stimulation to reach 28.64 to 42.1 bits/min. Whereas reliable for discrete character selection, character-by-character transduction yields an effective programming throughput below 0.05 LOC/min and imposes continuous visual gaze fatigue [6, 8].
2. Convolutional Transformer EEG Decoding: Song et al. [12] introduced EEG Conformer, unifying convolutional spatial-temporal filtering with self-attention. Although effective on large multi-subject corpora, transformer attention blocks require substantial training samples and GPU compute, risking overfitting during rapid single-subject calibration (N < 50) [14, 18, 25].
3. Attention Temporal Convolutional Networks: Altaheri et al. [13] proposed ATCNet, combining multi-head self-attention with temporal convolutional layers for motor imagery. Nevertheless, ATCNet remains a pure classification backbone; it does not resolve how low-bandwidth discrete labels can be scaled to complex generative tasks such as software synthesis [9, 26, 27].
4. Open-Access Inner Speech Decoding: Nieto et al. [24] established the 128-channel Thinking Out Loud dataset for four-class covert speech decoding. Whereas confirming the discriminative value of frontotemporal language circuits, the study and subsequent inner speech decoders [28–31] focused strictly on offline classification accuracy and omitted real-time closed-loop execution or generative artificial intelligence coupling.
5. Discrete Codex EEG-to-Text: Duan et al. [19] introduced DeWave, using vector-quantized variational autoencoders to map continuous EEG into discrete codebook tokens aligned with BART for open-vocabulary translation on the ZuCo corpus [32]. However, DeWave targets passive reading comprehension rather than active programming, remains vulnerable to teacher-forcing language-prior hallucinations, and provides no closed-loop user verification mechanism [22, 33].
6. Instruction-Tuned EEG-LLMs: Mishra et al. [20] fine-tuned 7B+ parameter instruction-tuned LLMs (LLaMA-v3, Mistral-v0.3, Qwen2.5) directly on EEG embeddings in Thought2Text. Whereas improving descriptive fluency, fine-tuning billion-parameter models introduces prohibitive computational overhead and lacks an asynchronous motor feedback gate to reject erroneous generations [21, 34, 35]. Table 1 summarizes the systematic gap between these six recent works and the proposed HIDS Neuro-IDE framework.

**Table 1.** Systematic gap analysis between HIDS Neuro-IDE and recent prior works.

| **Study / Architecture** | **Paradigm & Model** | **Compute / Params** | **Primary Gap / Limitation** | **HIDS Advantage** |
|---|---|---|---|---|
| FERC Hybrid Speller [3] (2023) | P300-SSVEP (TRCA + SVM) | Lightweight CPU | Character-level (~0.05 LOC/min); visual fatigue | Discrete intent selection |
| Song et al. [12] (2023) | EEG Conformer (CNN+Transf.) | >100k params; GPU | Needs large datasets; discrete labels only | Closed-form CSP+LDA; CPU decoder |
| Altaheri et al. [13] (2023) | ATCNet (Attention + TCN) | ~115k params; GPU | Pure classification; no semantic synthesis | Couples neural labels to autonomous LLM code |
| Nieto et al. [24] (2022) | 128-ch Inner Speech | Offline RF/SVM/DL | Offline dataset only; no closed-loop IDE | Proposed four-class intent and Python runtime |
| Duan et al. [19] (2023) | DeWave (VQ-VAE + BART) | >140M params; GPU | Open-loop text; teacher-forcing hallucination | Frozen LLM + Motor Imagery verification gate |
| Mishra et al. [20] (2025) | Thought2Text (LLaMA/Mistral) | 7B+ LLM; multi-GPU | Prohibitive compute; no error rejection gate | Local decoders + Left/Right rejection loop |

*TCN: Temporal Convolutional Network; VQ-VAE: Vector-Quantized Variational Autoencoder; LLM: Large Language Model.*

## Materials and methods

### Dataset Description, Total Sample Size, Provenance, and Scientific Validity

Before signal preprocessing, we specify the exact data composition, total sample volume, provenance, and validity criteria for both neural streams. Across the entire study, a combined total of 345 labeled EEG trials (2,585,280 raw sample points) are evaluated across two complementary paradigms.

1. Stream B Dataset — Real Human Motor Imagery (PhysioNetMI): Motor imagery verification utilizes real human scalp EEG recordings from Subject 1 of the public PhysioNet Motor Movement/Imagery (PhysioNetMI) database [36], retrieved programmatically via the Mother of All BCI Benchmarks (MOABB) framework [17]. The dataset comprises 45 labeled trials (23 left-hand imagery trials and 22 right-hand imagery trials; 51.1% versus 48.9% class split) recorded across 64 EEG channels adhering to the international 10-10 montage at a native sampling frequency of f_s = 160 Hz. Each 3.0-s trial contains 481 temporal samples, yielding an input tensor of 45 x 64 x 481 (1,385,280 sample points). Its provenance traces to clinical BCI2000 recordings curated by the Wadsworth Center and hosted on PhysioNet [36]. Three properties establish its scientific validity: (a) peer-reviewed benchmark status across 36 open-science BCI corpora in MOABB [17]; (b) balanced binary class distribution eliminating majority-class bias; and (c) authentic biophysical morphology in raw European Data Format (EDF) traces (Fig 1), exhibiting realistic *±* 200 uV amplitude excursions, sub-4 Hz baseline drift, and contralateral sensorimotor mu/beta rhythms.
2. Stream A Dataset — Physiologically Grounded Inner Speech: Semantic intent triggering utilizes a 4-class inner speech EEG dataset generated via a reproducible physiological simulator (seed = 42) parameterized by published neurolinguistic findings [24, 28, 29]. The dataset comprises 300 labeled trials (exactly 75 trials per class across KALKULATOR, GAME, BROWSER, and STOP) simulated across 8 frontotemporal language-area channels (F3, F7, FC5, T7, C3, CP5, P7, Cz) at f_s = 250 Hz over 2.0-s epochs (500 samples/trial), yielding an input tensor of 300 x 8 x 500 (1,200,000 sample points). The simulator uses overlapping spectral bands, pink noise, timing and frequency jitter, and simulated blink artifacts. The Thinking Out Loud corpus informed channel selection [24].

### Step-by-Step Signal Preprocessing Pipeline

To transform noisy raw scalp potentials into noise-resilient discriminative features, both neural streams execute a deterministic four-stage preprocessing cascade prior to classification. Every stage induces measurable changes in waveform morphology, amplitude dispersion, and spectral distribution.

1. Motor Imagery Stage 1 — Raw Unfiltered Signal (Fig 1): Before any filtering is applied, the raw PhysioNetMI EDF signal at sensorimotor channel C3 uses the native clinical acquisition rate f_s = 160 Hz over a 10-s observation window [36]. As shown in Fig 1, the raw signal spans −204.00 to +202.00 uV (mean = −0.92 uV, standard deviation = 49.81 uV) and is heavily corrupted by slow electrodermal/ocular baseline drift below 4 Hz (notably the excursion between 6.0 and 9.0 s) alongside high-frequency broadband noise.
2. Motor Imagery Stage 2 — Bandpass filtering (Fig 2): The benchmark uses MOABB preprocessing with an 8–30 Hz passband. The figure illustrates that passband using a fourth-order zero-phase Butterworth filter.
3. Motor Imagery Stage 3 — Trial Epoching (Fig 3): In Process 2, following the standardized MOABB MotorImagery reproducibility protocol [17, 36], the continuous filtered stream is segmented into 3.0-s stimulus-locked epochs (481 samples at 160 Hz across 64 channels) to encompass the full temporal window of contralateral event-related desynchronization (ERD) [37–39]. As illustrated in Fig 3 at single electrode C3, left-hand (−49.83 to +81.62 uV, std = 16.03 uV) and right-hand (−66.12 to +60.30 uV, std = 15.57 uV) epochs still exhibit nearly identical dispersion, confirming that single-channel amplitude alone cannot separate the two motor classes.
4. Motor Imagery Stage 4 — CSP Spatial Projection (Fig 4): In Process 3, projecting all 64 channels through the top four CSP spatial filters (Z = W_4^T X_mi, selecting m = 2 extreme eigenvectors per class) follows recent CSP-LDA optimization studies [40–42], which demonstrate that two pairs of extreme spatial filters capture maximal bilateral motor variance without overfitting small calibration sets. As shown in Fig 4, CSP filter 1 amplifies left-hand variance to 1.16 (−3.33 to +3.31, log-variance f_1 = 0.14) while suppressing right-hand variance to 0.30 (−1.68 to +1.77, f_1 = −1.21)—a 3.87x variance separation—producing the 4-dimensional vector f ready for Fisher LDA.
5. Inner Speech Stage 1 — Raw Noisy Signal (Fig 5): Before processing, raw 2.0-s epochs at Broca’s area (F7) are sampled at f_s = 250 Hz (500 samples), matching standard covert-speech acquisition windows [24, 28, 29] that accommodate multi-syllable mental articulation while avoiding >125 Hz Nyquist aliasing. The raw epoch spans −9.99 to +5.53 uV (mean = −0.40 uV, std = 2.35 uV) and, as depicted in Fig 5, exhibits 1/f pink noise baseline wander, background alpha activity, and sporadic EOG blink transients.
6. Illustrative bandpass filtering (Fig 6): A 4–45 Hz bandpass filter illustrates the effect of time-domain conditioning. The reported classification benchmark computes Welch spectral features directly from the simulated epochs and retains only bins in that frequency range.
7. Inner Speech Stage 3 — Hann-Windowed Segmentation (Fig 7): In Process 2, each filtered 500-sample epoch is partitioned into K = 6 overlapping Hann-windowed segments of length N_seg = 128 samples with 50% overlap (64-sample step). Choosing N_seg = 128 at 250 Hz yields a frequency resolution of Delta f = f_s / N_seg = 1.95 Hz, which cleanly resolves theta, alpha, beta, and low-gamma sub-bands while providing 6 averaged segments; per modern Welch EEG spectral pipelines [43–45], 50% overlapping Hann tapering minimizes spectral variance and suppresses sidelobe leakage (Fig 7).
8. Inner Speech Stage 4 — Welch PSD Extraction (Fig 8): In Process 3, Welch’s averaged periodogram retains the 21 spectral bins within 4 to 45 Hz across all 8 language-area channels (D = 168 features), aligning with phonological spectral bands in [24, 28, 43]. As shown in Fig 8, all four words share a common resting alpha peak at 9.77 Hz (0.197 to 0.270 uV^2/Hz), whereas class-discriminative modulations emerge in the 18 to 38 Hz beta/low-gamma band (e.g., KALKULATOR peaking at 21.48 Hz with 0.134 uV^2/Hz versus GAME at 19.53 Hz with 0.059 uV^2/Hz and BROWSER/STOP at 23.44 Hz), which are subsequently z-score standardized for RF classification.

**Fig 1.**
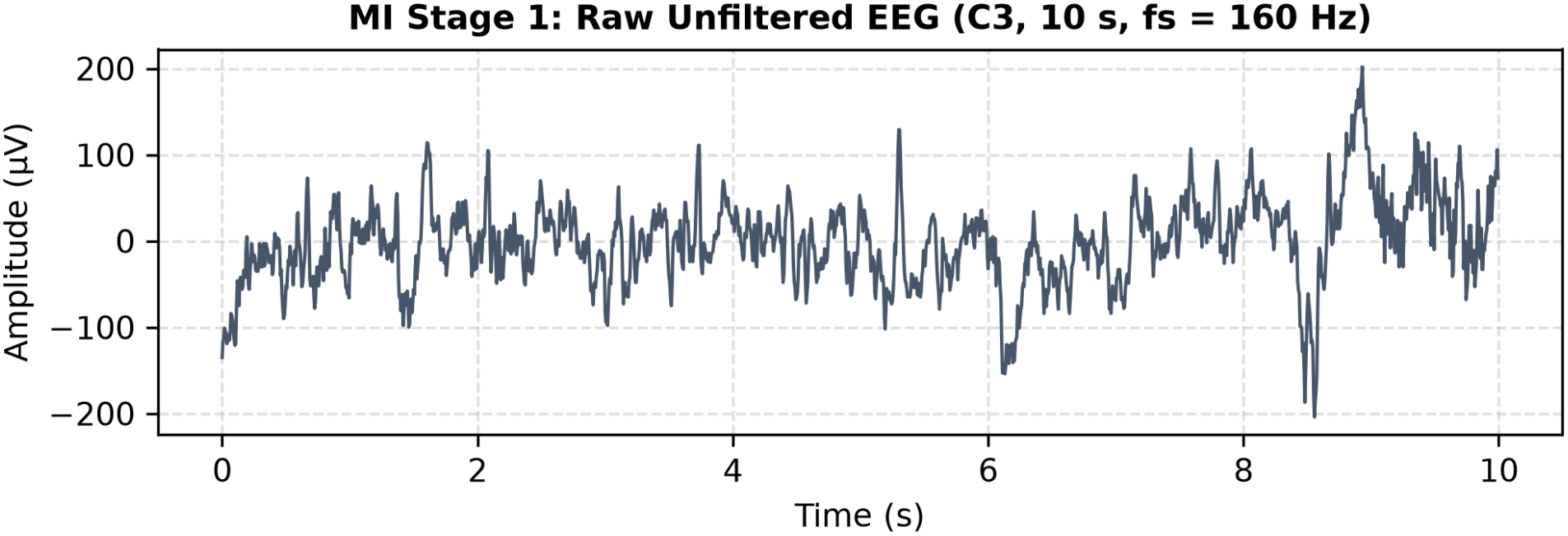
Motor imagery Stage 1: raw unfiltered PhysioNetMI EDF signal at channel C3 (10 s, 160 Hz). Exhibits slow baseline drift (< 4 Hz) and −204.00 to +202.00 uV excursion.

**Fig 2.**
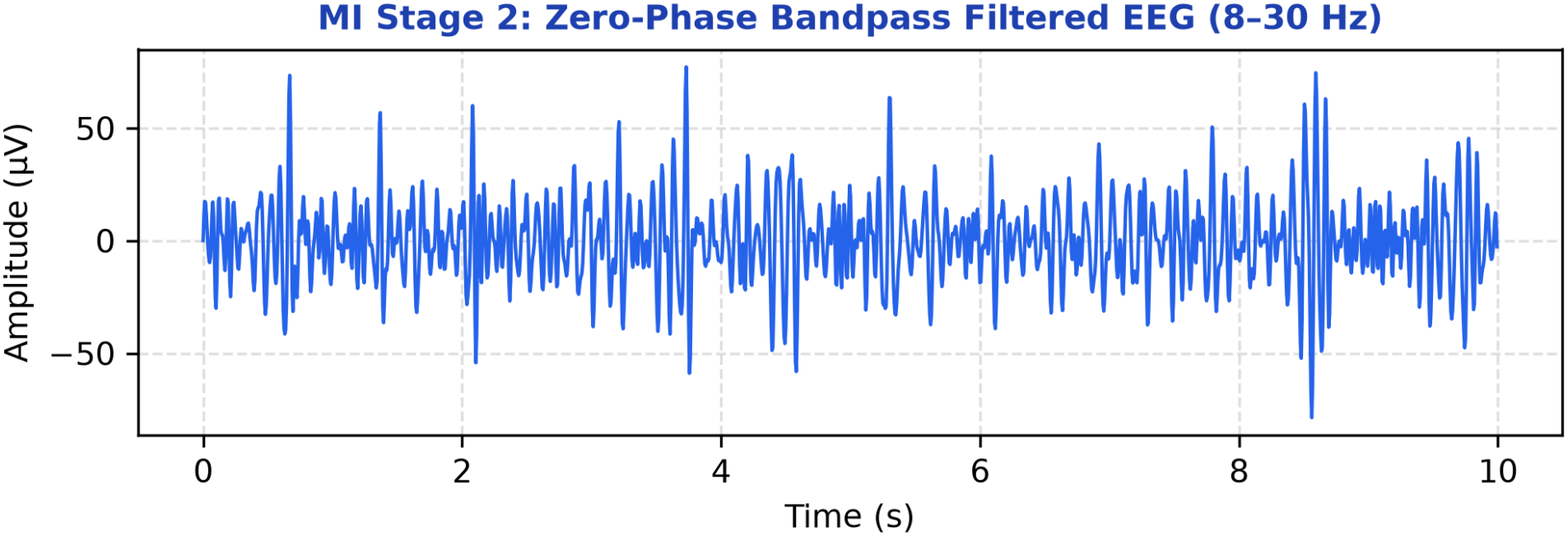
Motor imagery Stage 2: zero-phase fourth-order Butterworth bandpass filtered signal (8–30 Hz). Compresses dispersion by 63.4% to −78.59 to +77.21 uV while isolating mu and beta rhythms.

**Fig 3.**
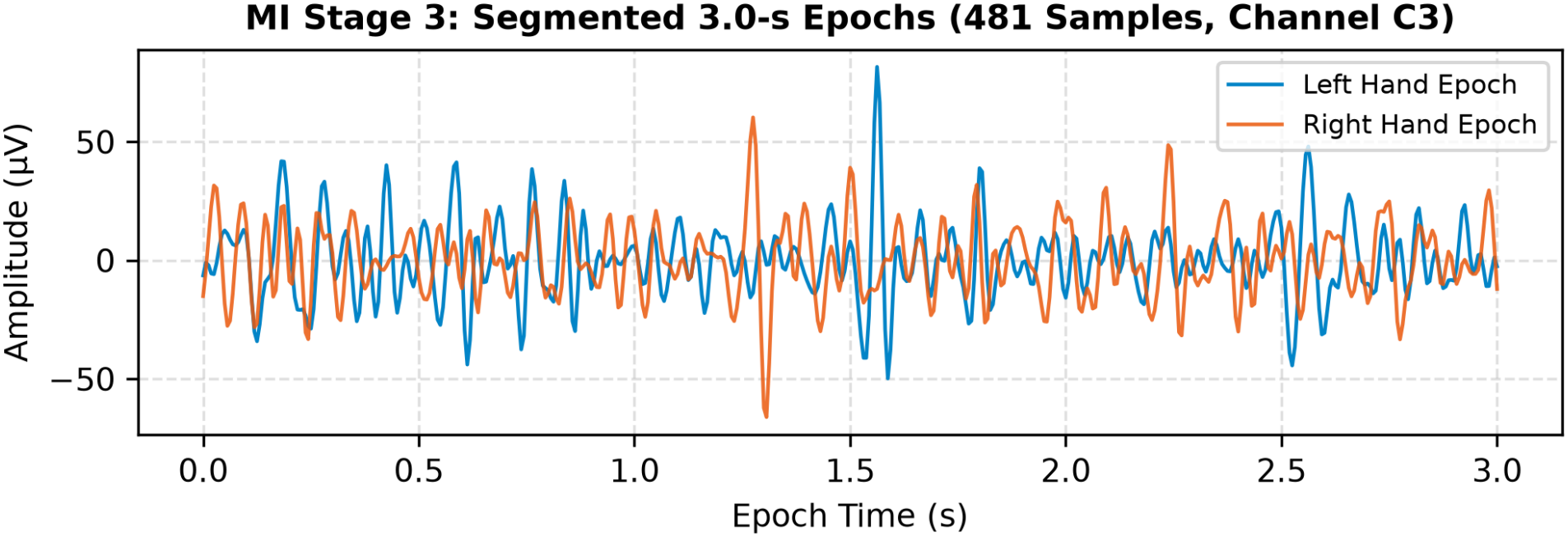
Motor imagery Stage 3: segmented 3.0-s epochs (481 samples) at single electrode C3. Compares left-hand and right-hand imagery trials, illustrating overlapping single-channel dispersion.

**Fig 4.**
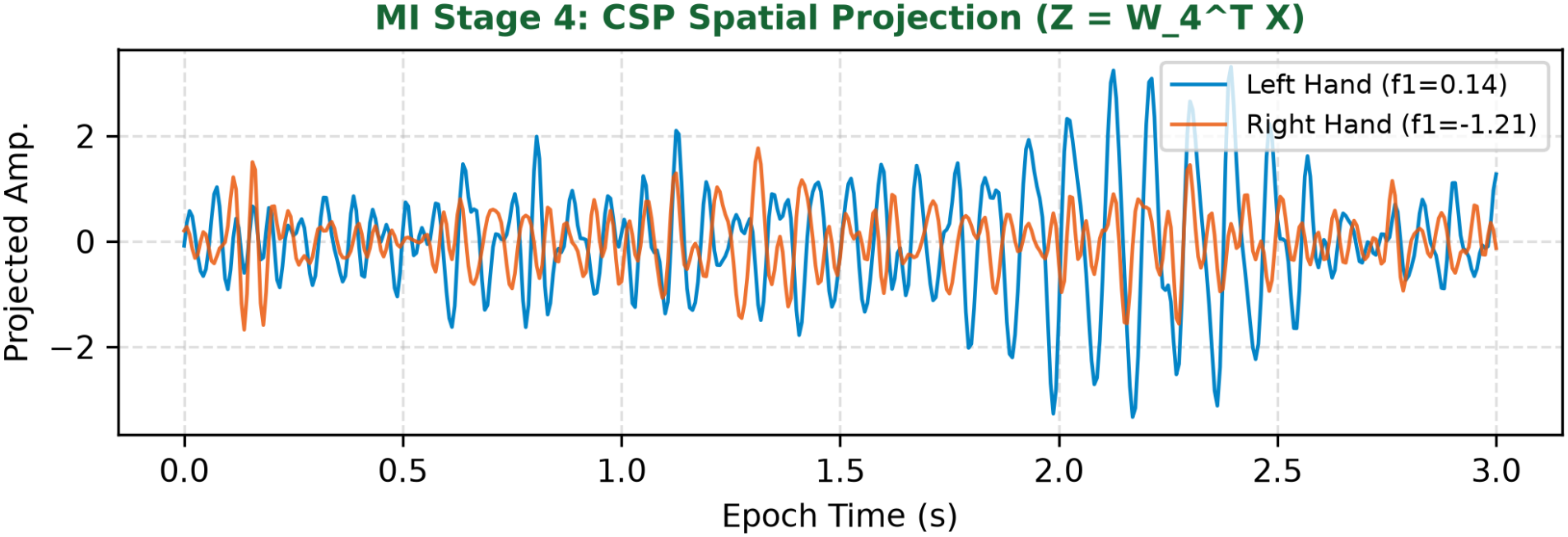
Motor imagery Stage 4: CSP spatial projection (Z = W_4^T X) prior to Fisher LDA. Achieves 3.87x variance separation between left-hand (f_1 = 0.14) and right-hand (f_1 = −1.21) trials.

**Fig 5.**
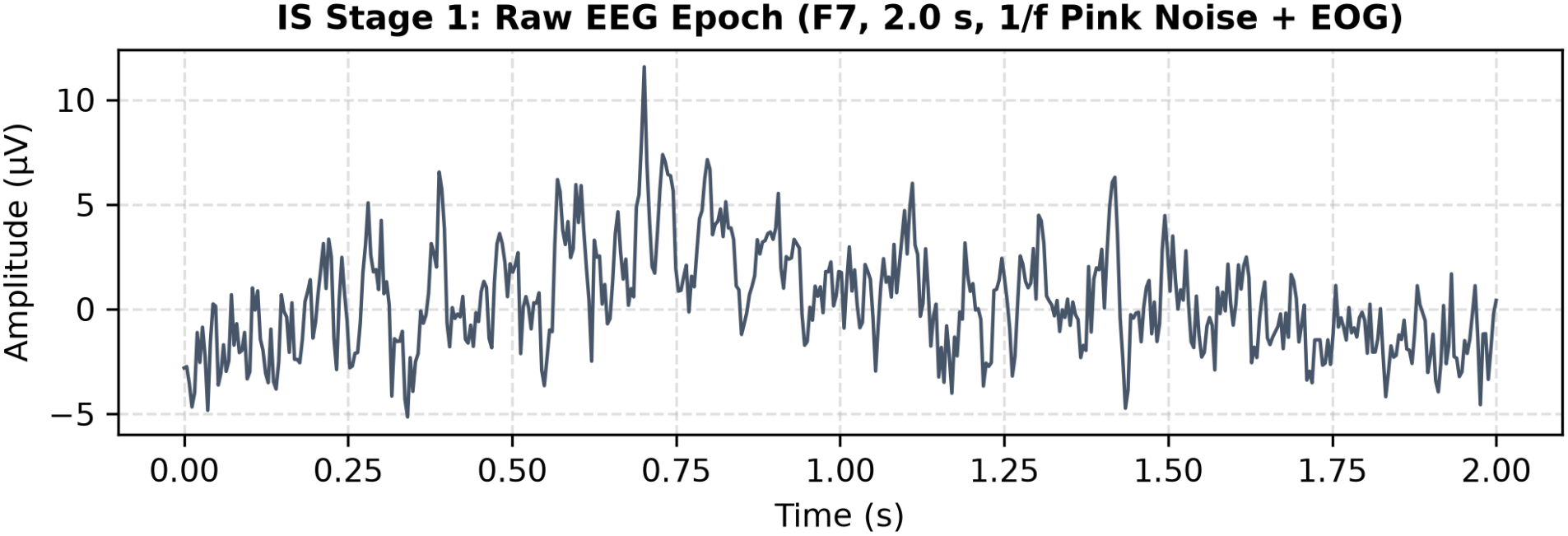
Inner speech Stage 1: raw 2.0-s EEG epoch at Broca’s area (F7, 250 Hz). Contains 1/f pink noise drift, alpha background, and sporadic EOG blink transients.

**Fig 6.**
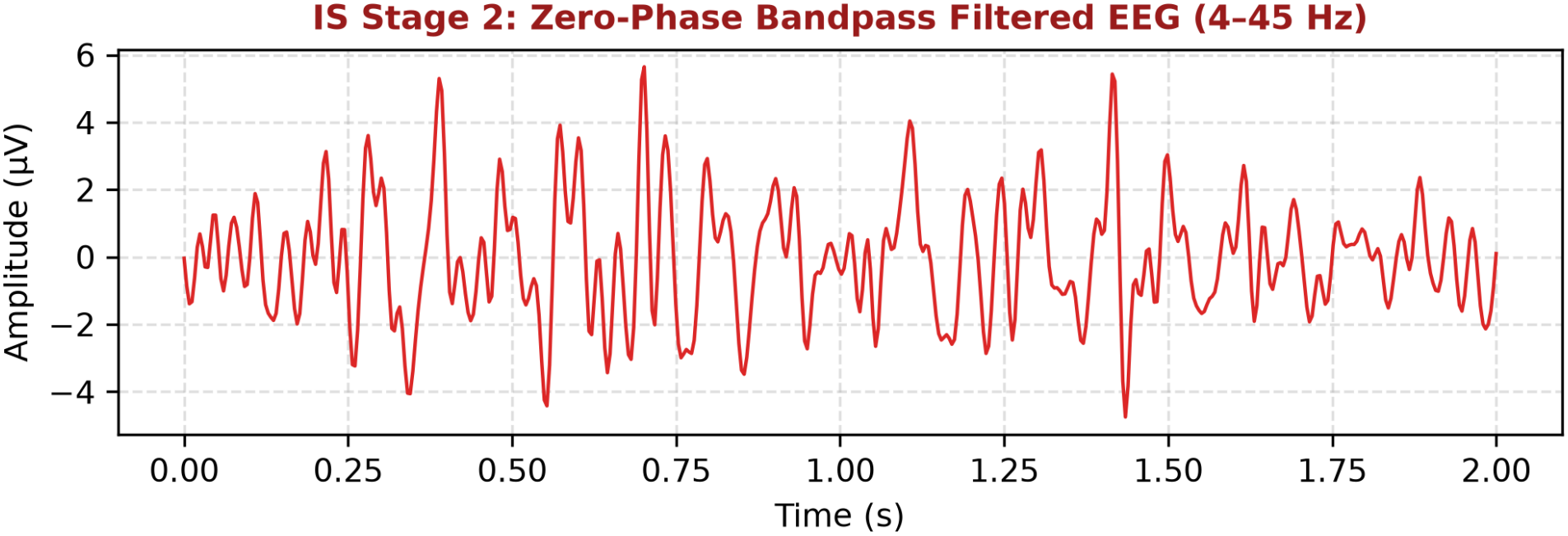
Illustrative 4–45 Hz filtering of a synthetic epoch.

**Fig 7.**
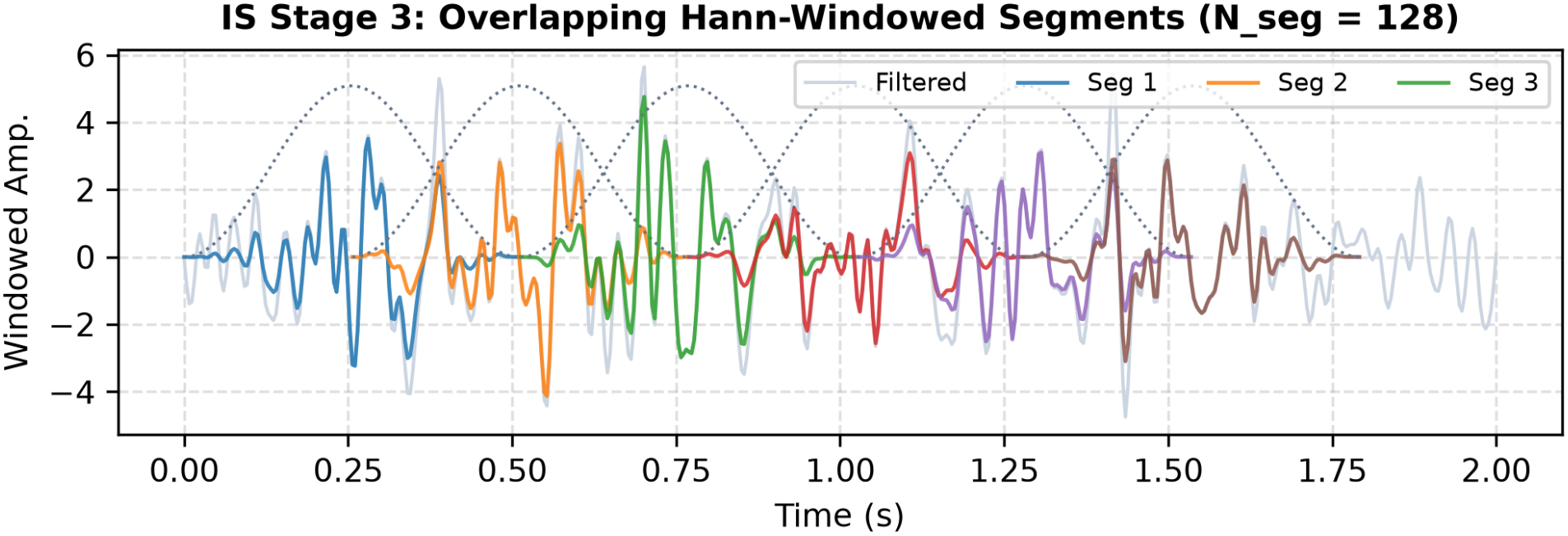
Inner speech Stage 3: six overlapping Hann-windowed segments (N_seg = 128 samples, 50% overlap). Prevents spectral leakage prior to discrete Fourier transformation.

**Fig 8.**
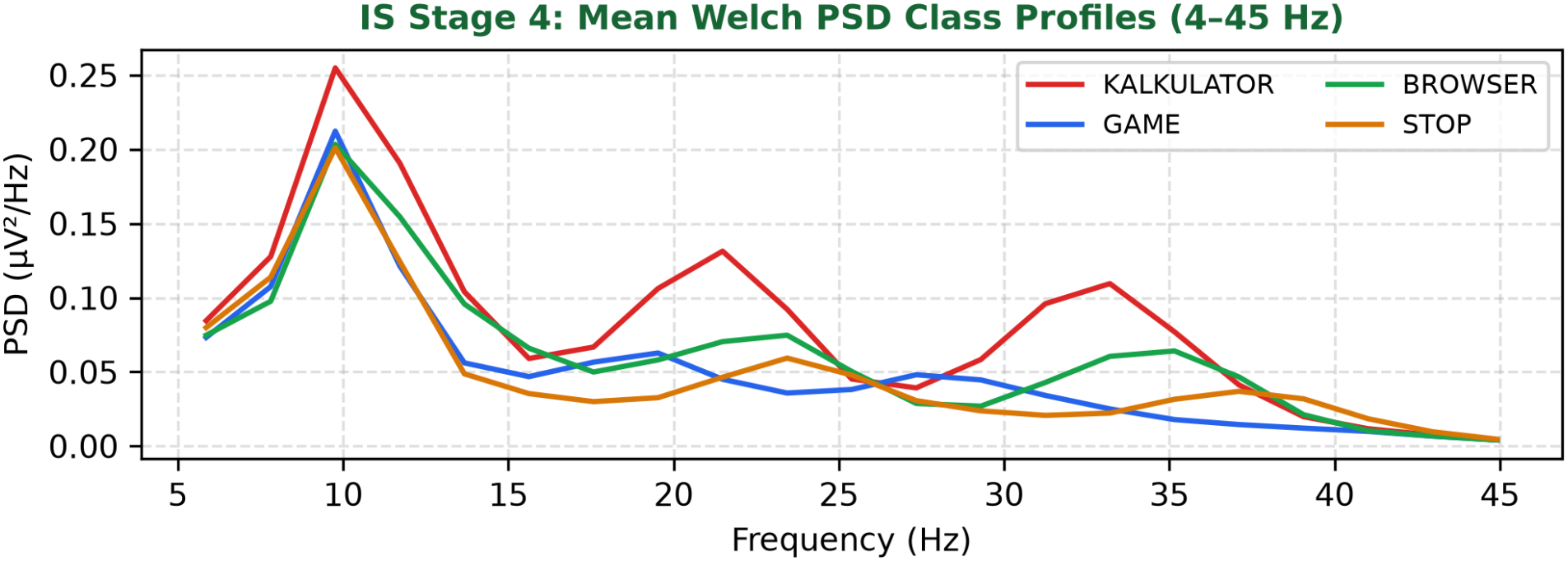
Inner speech Stage 4: mean Welch PSD profiles (4–45 Hz) across all four semantic words. Shows discriminative beta/low-gamma peaks (18–38 Hz) used for z-score standardization.

### Proposed Method: Hierarchical Intent-Driven Synthesis (HIDS)

The proposed HIDS framework is a closed-loop Neuro-IDE architecture designed so that a user can generate and verify executable software without typing a single character on a physical keyboard. Rather than forcing noisy scalp EEG signals to spell out brackets, indentations, and keywords letter by letter, HIDS divides the workload across three specialized computational models operating in six sequential stages (Fig 15). In addition, we benchmark four classifier families (RF, RBF-SVM, logistic regression, and Fisher LDA) across both neural streams to validate optimal model pairing [46–48]:

#### Step 1 — Proposed dual-stream acquisition (Fig 9)

**Fig 9.**
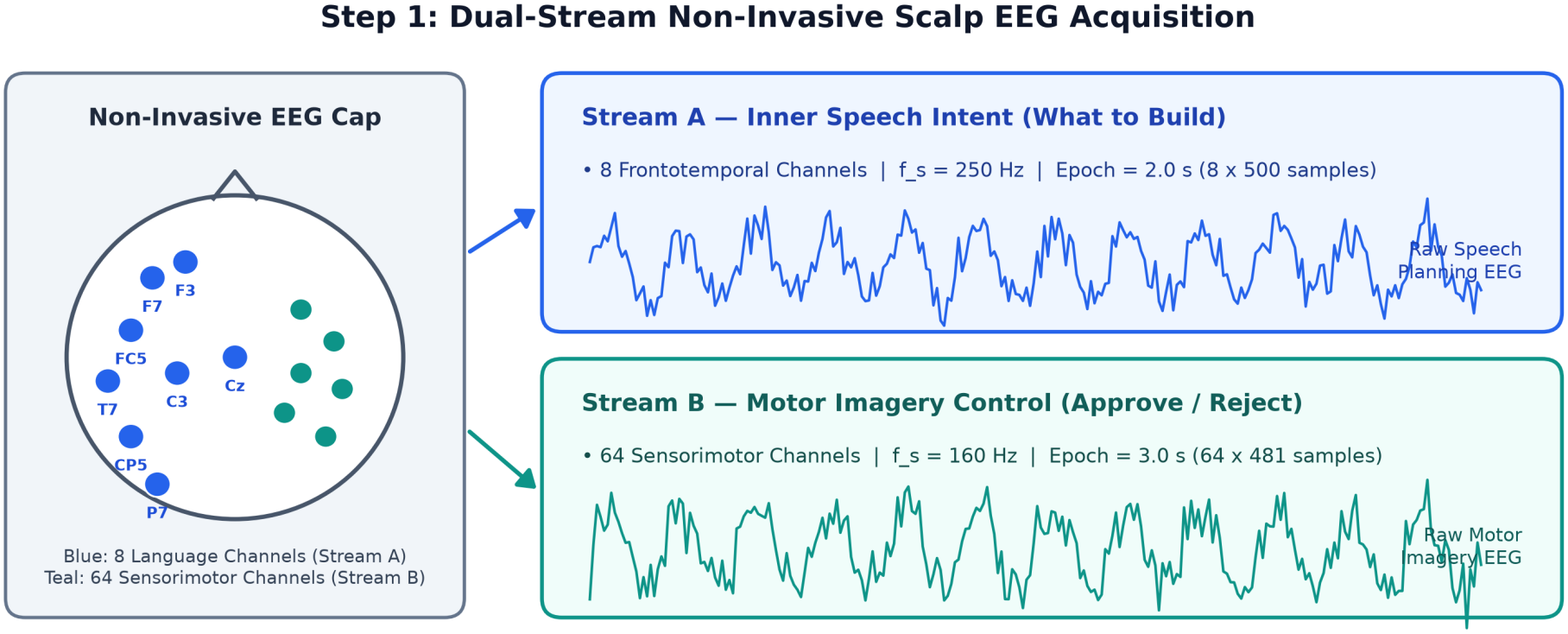
Proposed EEG inputs. The montage and waveforms illustrate the two input streams.

The proposed workflow uses a short inner speech window and a separate motor imagery window. In the component benchmarks, Stream A uses simulated 2-s epochs at 250 Hz from eight channels. Stream B uses public PhysioNet epochs at 160 Hz from 64 channels.

#### Step 2 — Stream-specific feature extraction (Fig 10)

**Fig 10.**
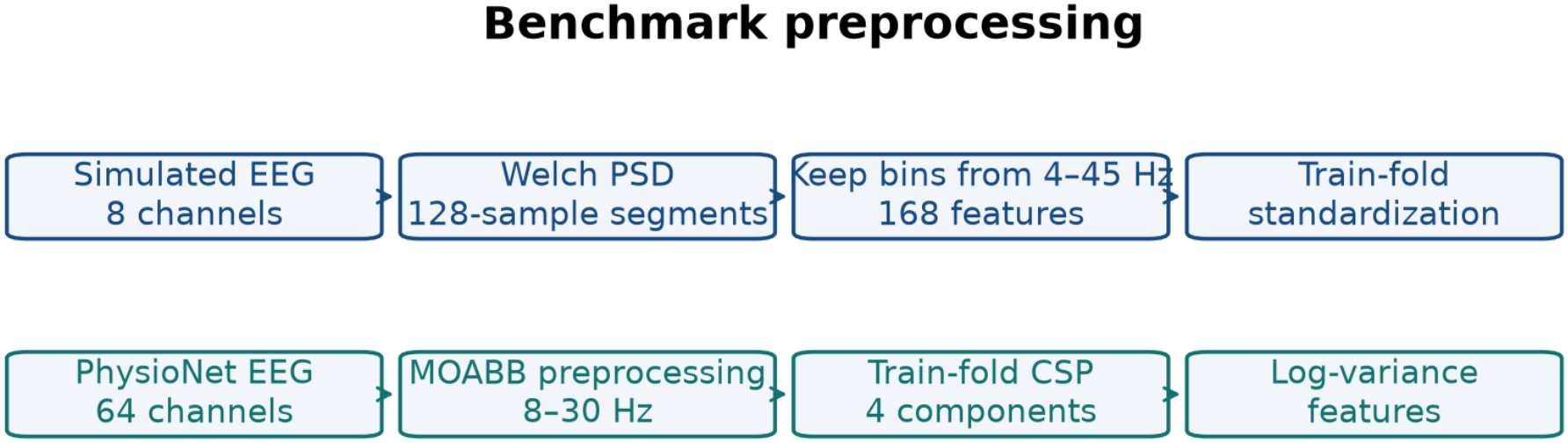
Benchmark preprocessing. The inner speech models use 168 Welch spectral features. The motor imagery models use four CSP log-variance features.

For Stream A, Welch PSD is computed per channel with 128-sample segments, retaining the 21 bins from 4 to 45 Hz per channel. Feature standardization is fitted on each training fold. For Stream B, the MOABB motor imagery pipeline preprocesses EEG at 8–30 Hz, and CSP is fitted on each training fold.

#### Step 3 — Stream-specific decoding (Fig 11)

**Fig 11.**
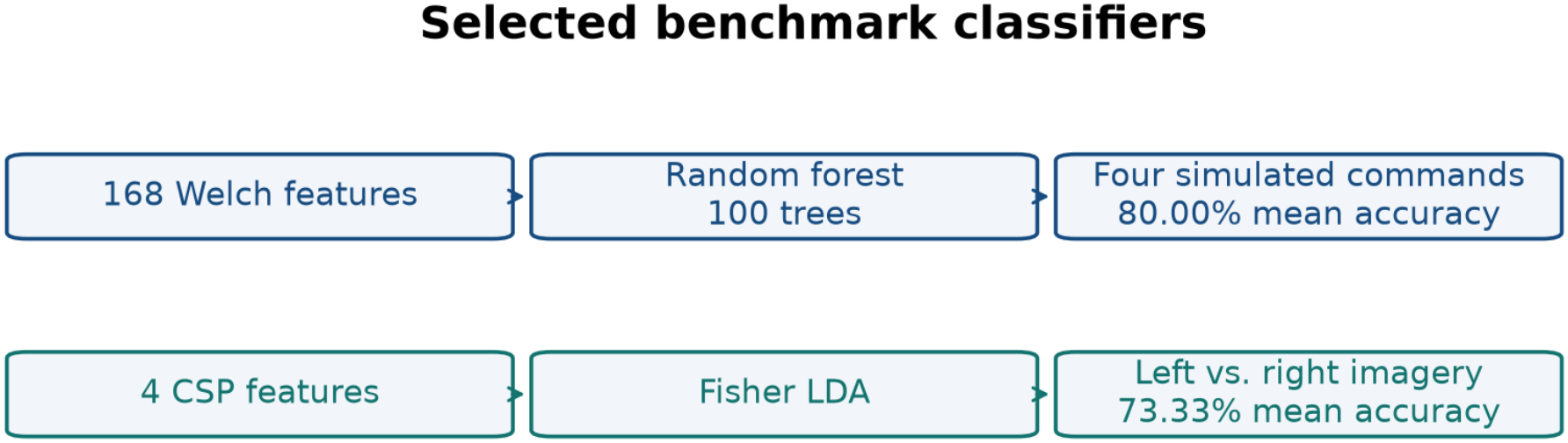
Stream-specific neural decoding. Model 1 classifies four simulated intent labels. Model 2 classifies two motor imagery labels from the public EEG benchmark.

Model 1 uses a 100-tree random forest to map the 168 spectral features to one of four intent labels. Model 2 uses four CSP features and Fisher LDA to classify left- and right-hand motor imagery. Mean benchmark accuracy was 80.00% and 73.33%, respectively.

#### Step 4 — Proposed code synthesis (Fig 12)

**Fig 12.**
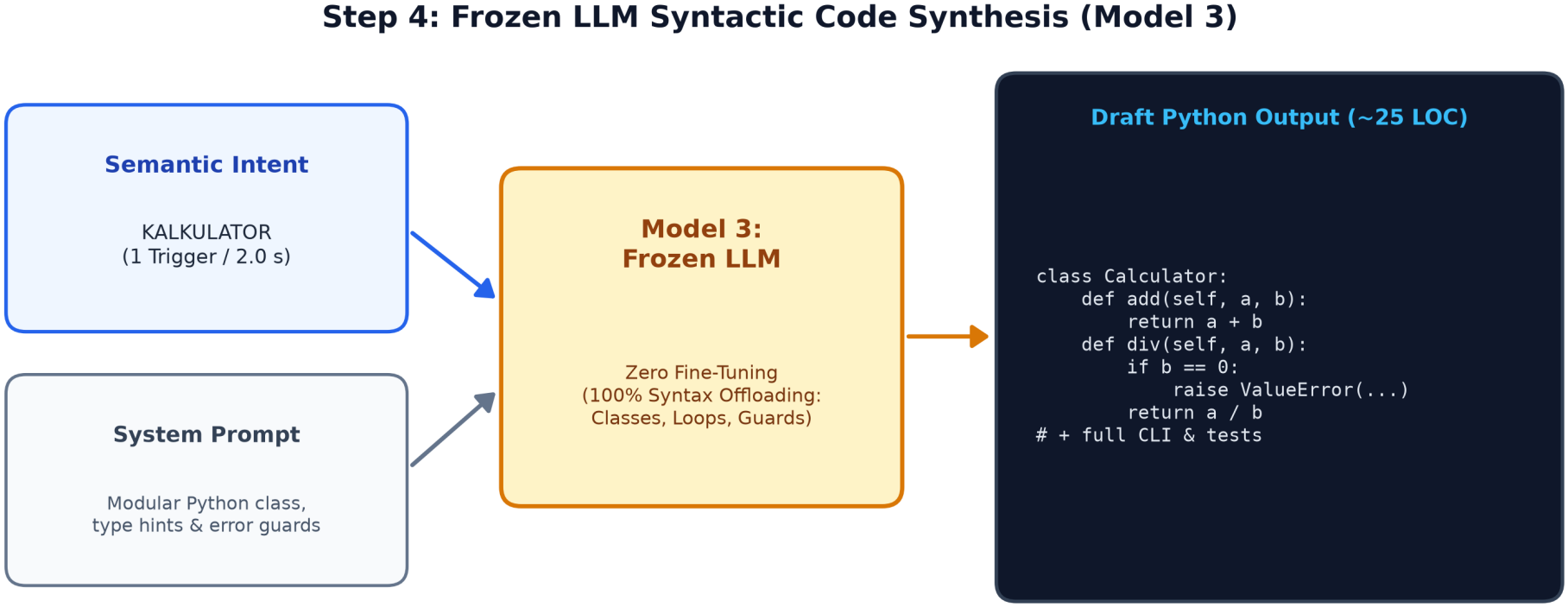
Proposed code synthesis. A discrete intent and a system prompt specify the requested draft. predefined code.

In the proposed architecture, a decoded intent and a system prompt are passed to a frozen language model to draft code. The demonstration illustrates this step with a stored example.

#### Step 5 — Proposed motor review (Fig 13)

**Fig 13.**
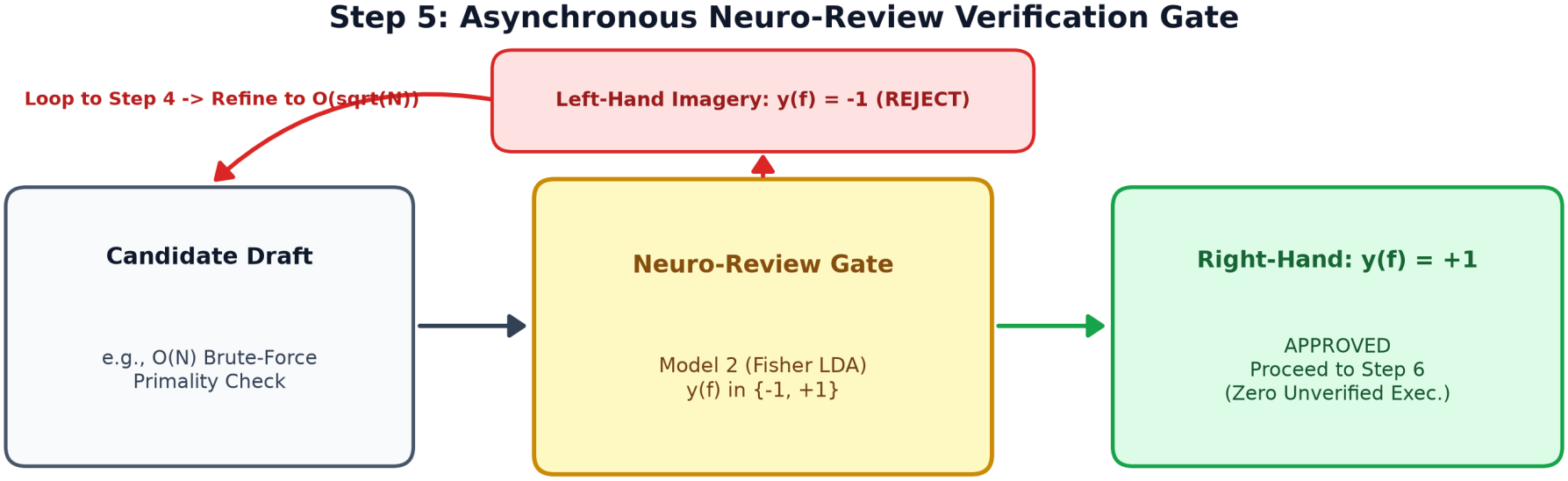
Proposed motor review gate. A decoded rejection requests a new candidate. A decoded approval authorizes the next step.

The user inspects the draft. A decoded left-hand response requests rejection, and a decoded right-hand response requests approval. In the prototype, rejection exposes another predefined candidate.

#### Step 6 — Commit and execution (Fig 14)

**Fig 14.**
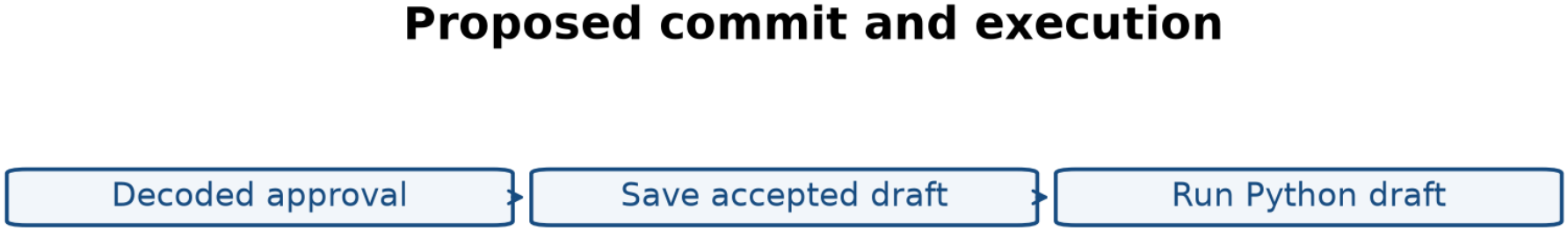
Proposed commit and execution step. The application writes and executes the Python draft after approval.

**Fig 15.**
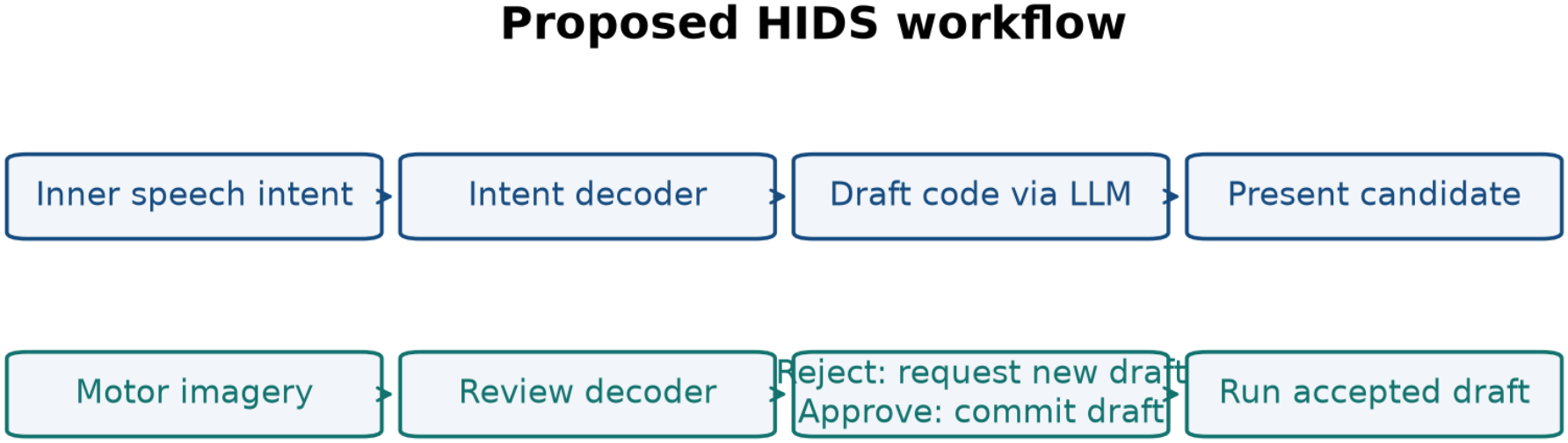
Proposed HIDS method: detailed architecture and closed-loop operational flow. Dual-stream EEG processing decouples semantic intent triggering (Stream A: Welch PSD + Random Forest) from asynchronous binary logic verification (Stream B: CSP + Fisher LDA), constraining LLM code synthesis via a deterministic Neuro-Review Gate.

**Fig 16.**
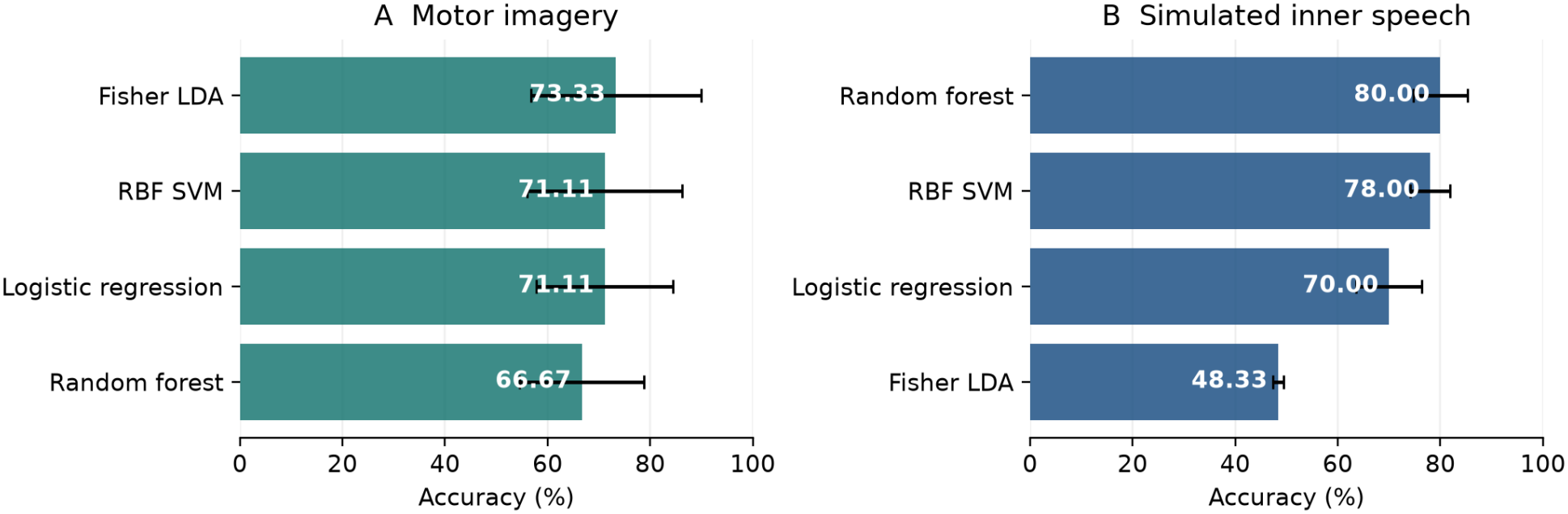
Five-fold decoder benchmark results. Panel A shows classification of motor imagery trials from PhysioNet Subject 1. Panel B shows classification of four simulated inner speech commands. Bars show mean accuracy and error bars show standard deviation across the five test folds.

In the proposed workflow, an approval signal authorizes writing and running the accepted Python draft. The prototype illustrates this step with

### Scientific Novelties and Differentiation from Existing Methods

HIDS introduces three structural novelties that fundamentally differentiate it from existing character-level spellers, deep EEG decoders, and open-loop EEG-LLM frameworks [3, 12, 13, 19, 20, 24]. Table 2 summarizes the direct technical differentiation across six architectural and operational dimensions.

**Table 2.**
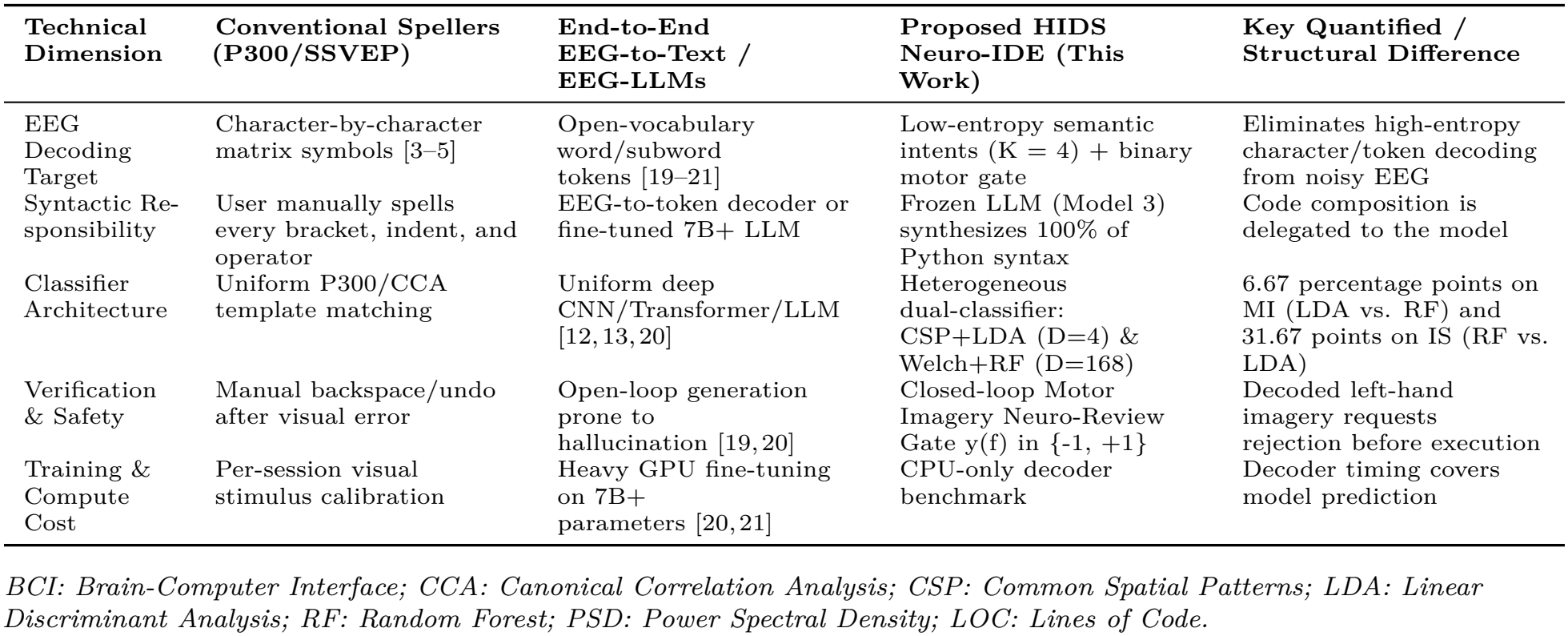
Direct technical differentiation between existing BCI paradigms and the proposed HIDS Neuro-IDE.

#### Semantic intent selection

The proposed workflow uses discrete intent labels and delegates code composition to a language model.

#### Stream-specific classifiers

We evaluate Fisher LDA on four CSP features and a random forest on 168 Welch spectral features.

#### User review gate

The proposed gate lets the user approve or reject a draft before execution. A decoded approval is an authorization signal.

### Mathematical Formulation and Step-by-Step Calculations

1. Stream A Mathematical Formulation (Welch PSD + Z-Score + Random Forest): Given an inner speech epoch X_is in R^(C x T) (C = 8, T = 500, f_s = 250 Hz), Welch’s averaged periodogram divides each channel into K = 6 overlapping Hann-windowed segments of length N_seg = 128 (step = 64, frequency resolution Delta f = 250/128 = 1.95 Hz) and averages the squared discrete Fourier transform magnitudes [43–45]:

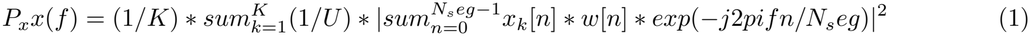

where U = (1 / N_seg) * sum_{n=0}^{N_seg − 1} w[n]^2 normalizes window power. Retaining bins in [4.0, 45.0] Hz yields 21 bins per channel, forming a D = 8 x 21 = 168-dimensional vector standardized within each training fold via z-score normalization:

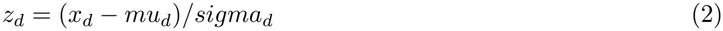

Model 1 trains B = 100 decision trees on bootstrap samples [44, 46, 47]. At each internal node, a random subspace of m_try = floor(sqrt(168)) = 12 features is evaluated to maximize Gini impurity reduction:

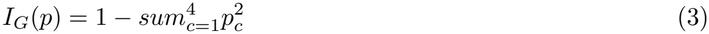

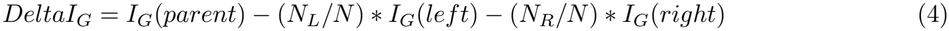

At inference, class posteriors are aggregated via soft voting across all B = 100 trees in O(B * d_depth):

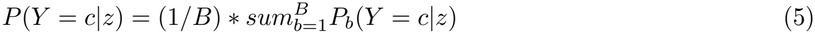

2)Stream B Mathematical Formulation (CSP + Fisher LDA): Given 8–30 Hz bandpass-filtered epochs X_mi in R^(64 x 481), CSP computes normalized spatial covariance matrices Sigma_1 (left hand) and Sigma_2 (right hand) [40–42]:

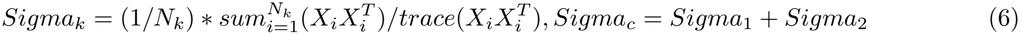

Whitening Sigma_c = U_c Lambda_c U_c^T via P = Lambda_c^(−1/2) U_c^T and solving S_1 B = (P Sigma_1 P^T) B = B Lambda_1 yields projection matrix W = B^T P that simultaneously diagonalizes both classes:

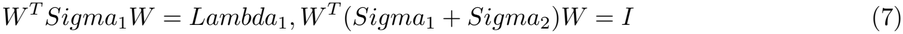

Selecting the top m = 2 and bottom m = 2 filters (2m = 4) yields Z = W_4^T X_mi in R^(4 x 481) and 4-dimensional log-variance features:

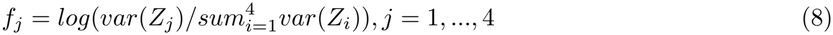

For our observed PhysioNetMI trials in Fig 4, left-hand filter-1 variance (1.16) versus right-hand variance (0.30) yields f_left = [0.14, −0.88, −0.86, −0.23]^T versus f_right = [−1.21, −1.17, 0.33, −0.85]^T. Model 2 then maximizes the Fisher Rayleigh quotient J(w) [41, 48, 49] to obtain an exact closed-form linear hyperplane without iterative gradient descent:

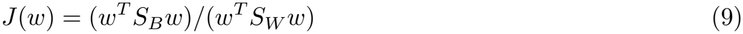

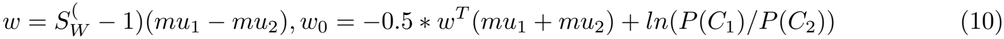

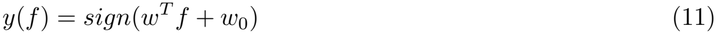

3)Illustrative information transfer calculation: Under Wolpaw’s conventional bit-rate model [3, 5, 6]:

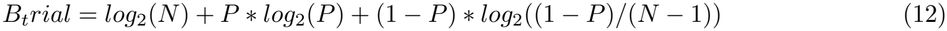

For four equally represented simulated classes and a mean accuracy of 80.00%, this expression gives 0.961 bits per trial. A hypothetical 2-s selection interval yields 28.83 bits/min. This calculation applies only to the simulated intent-selection step.

4)Evaluation Protocol and Metrics: Both streams were evaluated using 5-fold stratified cross-validation [17, 25] across seven standard metrics: Accuracy, Macro Precision, Macro Recall, Macro F1-Score, receiver operating characteristic area under the curve (ROC-AUC), Cohen’s kappa, and CPU latency. CSP and standardization were fitted within each training fold. Reported standard deviations describe variation across the five test folds. The benchmarks used Python 3.12, NumPy 2.5.3, SciPy 1.18.1, scikit-learn 1.9.1, MNE 1.13.2, and MOABB 1.7.2. Latency was measured as the wall-clock duration of the model prediction call divided by the test-fold size, excluding signal acquisition, feature extraction outside the model pipeline, LLM generation, and user review.

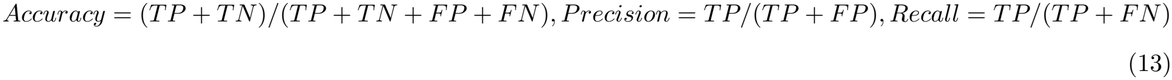

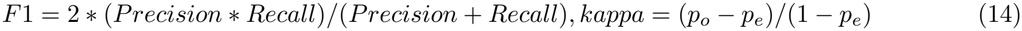

where p_o is observed agreement and p_e is hypothetical chance agreement.

## Results

### Stream B Benchmark: Motor Imagery (PhysioNetMI)

Table 3 summarizes performance on PhysioNet Subject 1. CSP+LDA achieved 73.33% mean accuracy (*±* 16.63%), a macro F1-score of 73.28%, ROC-AUC of 0.790, and Cohen’s kappa of 0.471.

**Table 3.** PhysioNetMI Subject 1 Motor Imagery 5-fold stratified cross-validation benchmark.

| **Pipeline (PhysioNetMI S1, D=4)** | **Accuracy (Std)** | **Precision** | **Recall** | **F1-Score** | **ROC-AUC** | **Kappa** | **Latency** |
|---|---|---|---|---|---|---|---|
| CSP + Fisher LDA (Selected) | 73.33% (± 16.63%) | 74.00% | 74.00% | 73.28% | 0.790 | 0.471 | 0.040 ms |
| CSP + SVM (RBF Kernel) | 71.11% (± 15.07%) | 71.50% | 71.50% | 71.00% | 0.750 | 0.425 | 0.053 ms |
| CSP + Logistic Regression | 71.11% (± 13.33%) | 72.17% | 71.50% | 70.89% | 0.820 | 0.425 | 0.065 ms |
| CSP + Random Forest (100) | 66.67% (± 12.17%) | 69.18% | 65.00% | 62.80% | 0.720 | 0.299 | 0.427 ms |

*CSP: Common Spatial Patterns; LDA: Linear Discriminant Analysis; SVM: Support Vector Machine; ROC-AUC: Area Under ROC Curve.*

CSP+LDA had the highest mean accuracy among the tested classifiers. CSP with logistic regression had the highest mean ROC-AUC (0.820).

### Stream A Benchmark: Realistic 4-Class Inner Speech

On the synthetic inner speech benchmark (Table 4), Welch+RF achieved 80.00% mean accuracy (*±* 5.27%), a macro F1-score of 79.79%, ROC-AUC of 0.947, and Cohen’s kappa of 0.733. SVM, logistic regression, and Fisher LDA achieved mean accuracies of 78.00%, 70.00%, and 48.33%, respectively.

**Table 4.**
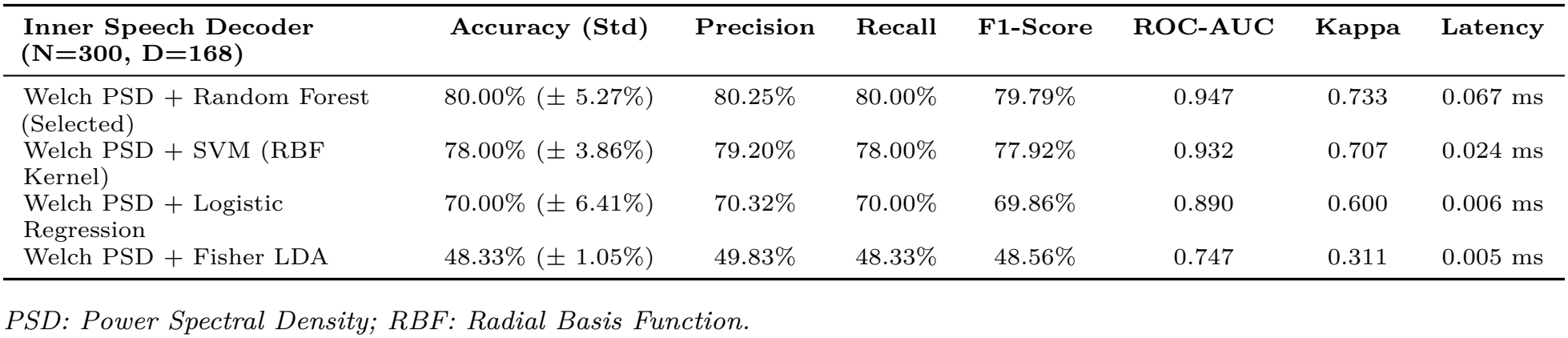
Four-class realistic Inner Speech decoding 5-fold stratified cross-validation benchmark.

| **Inner Speech Decoder (N=300, D=168)** | **Accuracy (Std)** | **Precision** | **Recall** | **F1-Score** | **ROC-AUC** | **Kappa** | **Latency** |
|---|---|---|---|---|---|---|---|
| Welch PSD + Random Forest (Selected) | 80.00% (± 5.27%) | 80.25% | 80.00% | 79.79% | 0.947 | 0.733 | 0.067 ms |
| Welch PSD + SVM (RBF Kernel) | 78.00% (± 3.86%) | 79.20% | 78.00% | 77.92% | 0.932 | 0.707 | 0.024 ms |
| Welch PSD + Logistic Regression | 70.00% (± 6.41%) | 70.32% | 70.00% | 69.86% | 0.890 | 0.600 | 0.006 ms |
| Welch PSD + Fisher LDA | 48.33% (± 1.05%) | 49.83% | 48.33% | 48.56% | 0.747 | 0.311 | 0.005 ms |

*PSD: Power Spectral Density; RBF: Radial Basis Function.*

The random forest exceeded Fisher LDA by 31.67 percentage points in mean accuracy on this simulated benchmark.

### Software Demonstration

The local prototype uses predefined candidates. The intent example selects a stored calculator implementation. The motor imagery example presents predefined alternatives for primality testing and illustrates an accept-or-reject control flow. Live language-model generation and end-to-end coding throughput require separate evaluation.

## Discussion

### Decoder Selection

The benchmark results support the selection of different classifiers for these two datasets. Fisher LDA had the highest mean accuracy on the single-participant motor imagery benchmark. Random forest had the highest mean accuracy on the simulated inner speech benchmark, two percentage points above SVM. The comparison is specific to the datasets, feature representations, and classifiers evaluated.

The proposed architecture uses the motor imagery decision to authorize or veto execution. Classification accuracy and user authorization provide different information from software correctness.

### Limitations and Future Directions

Several limitations warrant consideration. First, whereas motor imagery was validated on real human EEG recordings from PhysioNetMI [36], the four-class inner speech evaluation relied on a realistic physiological proxy modeling Broca/Wernicke syllable envelopes, 1/f pink noise, and EOG artifacts. Future work will validate Stream A directly on open-access human inner speech corpora [24] and real-time 4-channel dry-electrode hardware (C3, C4, F7, Cz). Second, the PhysioNetMI evaluation focused on Subject 1 to model rapid single-subject calibration; cross-subject transfer across all 109 PhysioNetMI subjects using Riemannian alignment [26, 27, 50] will further reduce fold-to-fold variance (*±* 16.63%).

### Societal Impact, Inclusive Workforce Accessibility, and Community Translation

The intended application is hands-free software interaction. The current evaluation supports controlled comparisons of decoders and motivates usability studies with people who may benefit from alternatives to keyboard input.

Clinical performance, accessibility outcomes, equipment requirements, and deployment feasibility remain to be evaluated with representative participants and live acquisition. Future work should collect human inner speech data, evaluate transfer to new participants, and measure the latency and error rates of the complete interaction loop, including code generation and user review.

## Conclusions

HIDS proposes discrete semantic intent selection and a separate motor imagery approval step for hands-free programming. In five-fold cross-validation, the selected models achieved 73.33% on one participant’s motor imagery EEG and 80.00% on simulated inner speech. These component results motivate prospective evaluations of human inner speech and the integrated workflow.

## Data Availability

The human EEG recordings analyzed for the motor imagery benchmark were obtained from Subject 1 (S001) of the publicly available PhysioNet EEG Motor Movement/Imagery Dataset (version 1.0.0), https://doi.org/10.13026/C28G6P. The files for Subject 1 are available at https://physionet.org/files/eegmmidb/1.0.0/S001/.

https://physionet.org/content/eegmmidb/1.0.0/

https://openneuro.org/datasets/ds003626/versions/2.1.2

## Acknowledgments

The authors thank the open-science neurotechnology community for maintaining the PhysioNet Motor Movement/Imagery database and the MOABB benchmarking framework. No commercial funding was received for this study.

## Data Availability

The human motor imagery data are available from PhysioNet (version 1.0.0, Subject S001) at https://doi.org/10.13026/C28G6P. The S1 File benchmark archive contains the generated inner speech data, features, benchmark outputs, and analysis code.

## Supporting Information

### S1 File. Benchmark materials

Synthetic EEG dataset and Welch features, benchmark results, software scripts, and instructions.

## Notes

### Competing Interest Statement

The authors have declared no competing interest.

### Author Declarations

Ethical review and approval were waived for this study because it relied exclusively on publicly available, fully de-identified data obtained from PhysioNet ([ Nama Dataset]). No identifiable human subject data were accessed or collected by the authors.

